# Wearable-Derived Sleep, Activity, and Heart Rate Correlates of Depressive and Manic Symptom Severity in Bipolar I Disorder: Data from the BD^2^ Integrated Network

**DOI:** 10.64898/2026.12.21.26371115

**Authors:** Sarah H. Sperry, Anastasia K. Yocum, Jack DiCarlantonio, Hossam M. Ali, Benjamin Baird, Aroldo Dargél, Jess G. Fiedorowicz, Fernando S. Goes, Robert Gonzalez, Jennifer L. Kruse, Francisco Romo-Nava, Balwinder Singh, Marco Solmi, Brittany Wolff, Jessica M. Lipschitz

## Abstract

**Background:** Wearable devices may characterize mood symptom burden in bipolar I disorder (BD-I), but associations may differ by mood polarity and level of analysis. We examined between-person and within-person associations of wearable-derived means and variability with depressive and (hypo)manic symptoms.

**Methods:** The multisite longitudinal BD^2^ cohort included 218 participants with BD-I contributing 1,446 assessments. Participants wore Fitbit devices and completed biweekly symptom questionnaires (PHQ-9, PMQ-9). Means and standard deviations of 11 sleep, activity, and heart rate features were calculated over 14 days preceding assessments. Mixed-effects models separated between-person and within-person components, adjusted for age, sex, lithium, and antipsychotic use, and applied false discovery rate correction.

**Results:** Greater between-person variability in sleep duration, bedtime, sleep efficiency, deep sleep percentage, and sedentary time was associated with higher depressive symptoms. Within-person increases in steps and average heart rate were associated with lower depressive symptoms; no within-person sleep associations were significant. Higher (hypo)manic symptoms were associated with shorter-than-usual sleep, earlier waking, higher sleep efficiency, less time awake, more steps, and greater variability in sleep efficiency and time awake. Between-person associations involved greater sleep efficiency and heart rate variability and lower rapid eye movement sleep percentage. Excluding questionnaire sleep items minimally changed standardized coefficients; all significant within-person associations persisted.

**Conclusions:** Sleep variability characterized depressive symptom burden between individuals, whereas sleep and activity changes accompanied (hypo)manic symptoms within individuals. Within-person associations were small. Distinguishing levels of analysis is essential when evaluating wearable features for individualized monitoring. Prospective, person-specific validation remains necessary before clinical application.

**Highlights:**

- Wearable associations differed by mood polarity and level of analysis
- Greater sleep variability characterized depressive burden between individuals
- Within-person decreases in steps were associated with higher depression
- Shorter sleep and more steps were associated with higher manic symptoms

## Introduction

Bipolar I disorder (BD-I) is a chronic psychiatric condition characterized by recurrent episodes of depression and (hypo)mania, affecting an estimated 1–3% of the global population(Singh et al., 2025; Vieta et al., 2018). BD-I is associated with substantial cognitive and functional impairment, medical comorbidity, elevated suicide risk, and reduced life expectancy(Dome et al., 2019; Hoang et al., 2011; Singh et al., 2025). Much of this burden extends beyond acute mood episodes, as individuals with BD spend substantial periods experiencing subsyndromal or other psychiatric (e.g., anxiety) symptoms that continue to disrupt functioning(Judd et al., 2002; Sperry et al., 2024; Strejilevich et al., 2013; Stromberg, Yocum, et al., 2025). Examining how behavioral and physiological features relate to symptom severity across the continuum of mood disturbance, rather than to categorical episodes alone, may therefore better characterize illness course. Digital phenotyping, particularly through wearable devices, offers an opportunity to examine these relationships through repeated, naturalistic measurement of sleep, physical activity, and heart rate(Torous et al., 2016; Torous et al., 2017).

Sleep disturbance is a core feature of BD, although its presentation differs across mood states(Alloy et al., 2017; Harvey, 2008). (Hypo)mania commonly involves a reduced need for sleep, whereas bipolar depression can involve insomnia or hypersomnia(Association, 2013; Harvey, 2008; Marchetti et al., 2025). Greater (hypo)manic symptom severity may therefore be associated with shorter total sleep time (TST), whereas depressive symptom severity may be associated with shorter or longer sleep duration and disrupted sleep continuity. However, sleep disturbances also persist during euthymia, suggesting that some sleep characteristics may reflect enduring illness-related features rather than current mood symptoms alone(Ng et al., 2015).

Physical activity may similarly demonstrate mood-specific and shared associations with depressive and (hypo)manic symptoms. Increased psychomotor activity is commonly experienced during (hypo)mania, whereas fatigue and psychomotor slowing are characteristic of depression(Harvey, 2008; Marchetti et al., 2025). Consistent with this, individuals with BD tend to exhibit lower daily step counts and fewer very active minutes than unaffected volunteers (Janney et al., 2014; Stromberg, Bohnert, et al., 2025; Vancampfort et al., 2016). As with sleep, however, reduced activity may persist outside acute mood episodes, complicating its interpretation as an indicator of current symptom severity.

Changes in heart rate have also been linked to mood disturbance in BD, although the extent to which these associations differ by mood polarity remains unclear(Henry et al., 2010). Much of this literature has focused on heart rate variability (HRV), an index of autonomic regulation reflecting variation in intervals between successive heartbeats(Shaffer & Ginsberg, 2017).

Average heart rate offers a complementary, more readily available feature for wearable-based monitoring. Emerging evidence has linked average heart rate to manic symptoms and resting heart rate to depressive symptoms(Lipschitz et al., 2025). However, these relationships remain understudied, particularly in naturalistic settings and over extended monitoring periods.

Average levels alone may not capture the dynamic nature of mood disturbance in BD. The Social Zeitgeber Theory of BD suggests that disruptions in the regularity of daily behaviors and sleep may contribute to mood symptoms and increase risk for mood episodes(Ehlers et al., 1988; Grandin et al., 2006). The intraindividual standard deviation of Fitbit-derived features provides a measure of day-to-day variability by characterizing their dispersion over time(Jahng et al., 2008). For example, two individuals may have similar average sleep duration but differ substantially in day-to-day sleep consistency. Greater variability may reflect disruptions in behavioral and physiological regulation that are not apparent from average levels alone(Sperry & Kwapil, 2021).

Both average levels and variability can be examined between and within persons. Between-person associations assess whether individuals with higher average levels or greater variability experience greater mood symptom severity; within-person associations assess whether deviations from an individual’s typical pattern covary with symptoms. These associations are conceptually distinct and may reflect different processes(Curran & Bauer, 2011; Wang & Maxwell, 2015). Distinguishing them helps separate relatively stable characteristics associated with symptom burden from dynamic changes that covary with current symptom severity.

The present study addresses these gaps using data from the Breakthrough Discoveries for Thriving with Bipolar Disorder (BD^2^) study, a large multisite longitudinal cohort of individuals with BD-I with comprehensive clinical and digital phenotyping(Baxi et al., 2025). Participants wore Fitbit devices between study visits while completing biweekly self-report assessments of depressive and (hypo)manic symptom severity. Using the 14 days of wearable data preceding each symptom assessment, we computed the average level and day-to-day variability of Fitbit-derived sleep, physical activity, and heart rate features and decomposed each into between-person and within-person components. By modeling depressive and (hypo)manic symptoms separately, this study aimed to identify behavioral and physiological features with similar or distinct associations with mood symptom severity across polarities and levels of analysis.

## Methods

### Participants and Study Design

Participants were enrolled in the BD^2^ study, a multisite, longitudinal cohort study conducted across eleven clinical sites in the United States(Baxi et al., 2025). BD^2^ was approved by a centralized BRANY IRB (File #23-08-719) as well as IRBs at each individual site (University of California, Los Angeles, Johns Hopkins Medical Institutions, University of Michigan, Brigham and Women’s Hospital/Mclean Hospital, Mayo Clinic, The University of Texas Health Science Center at Houston). This study uses the inaugural data release, which included 615 participants. Eligible participants were between ages 18 and 75 and had a diagnosis of BD-I confirmed using the Structured Clinical Interview for DSM-5 Research Version (SCID-5-RV). The analytic sample comprised 218 participants (1,446 assessment occasions) who had at least one mood assessment preceded by a 14-day window containing at least seven nights of valid Fitbit sleep data (see Fitbit-derived features; CONSORT diagram in Figure 1; see Supplemental Tables 1-2 for data coverage and missingness).

**Figure 1.**
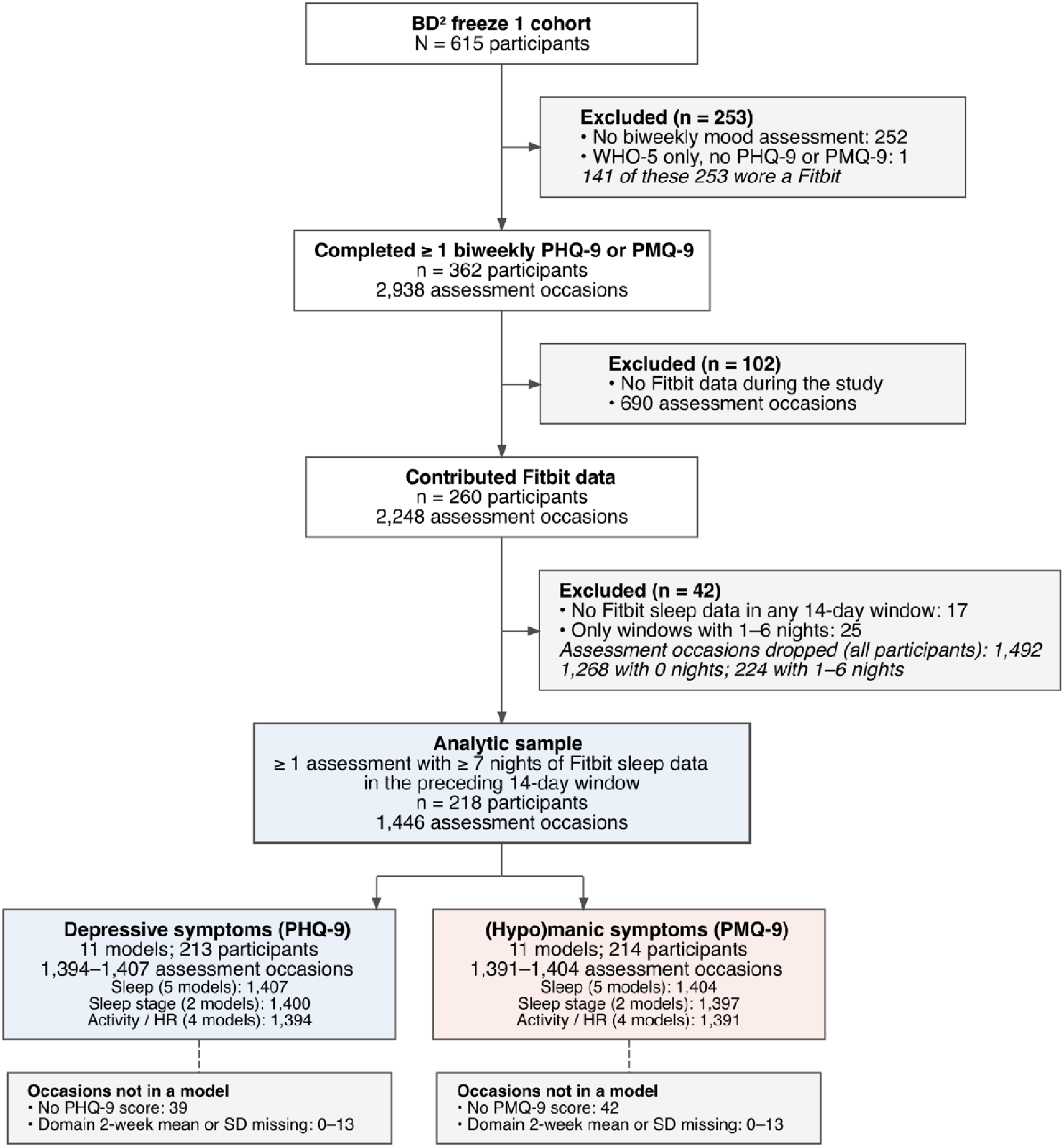
**Consort Diagram**

### Self-report measures

Depressive symptoms were assessed biweekly using the Patient Health Questionnaire-9 (PHQ-9)(Kroenke et al., 2001). (Hypo)manic symptoms were assessed biweekly using the Patient Mania Questionnaire-9 (PMQ-9)(Cerimele et al., 2022). Because each instrument includes an item addressing sleep (PHQ-9 item 3; PMQ-9 item 1), total scores excluding that item were also computed for sensitivity analyses (Supplementary Table 3). Self-report data were obtained from REDCap and the HealthRhythms mobile application and merged using unique participant identifiers. When assessment dates differed between instruments within an apparent assessment occasion, the earliest available date was used.

### Fitbit-derived features

Participants wore a Fitbit Inspire 3 device (model FB424, Google LLC, Mountain View, CA). Fitbit data were extracted via Fitabase and processed using a standardized preprocessing pipeline (https://github.com/prechter-data-team/BD2_FitBit_Preprocessing_Pipeline ;(Sperry et al., 2026). Nights flagged for heart rate lapses, classified as naps, or not identified as the primary sleep bout were excluded. Physical activity records with insufficient device wear time (<75%) were excluded. Sleep and activity records were merged using the night-before-sleep date to create a unified daily dataset. For each mood assessment, the observation window was the 14 days preceding the assessment date (the assessment day itself was excluded). To ensure adequate wear, an assessment occasion was retained only if its window contained at least seven nights of valid Fitbit sleep data. This criterion was applied to all Fitbit features, so that every model drew on the same set of assessment occasions. For each retained 14-day observation window, mean levels and intraindividual standard deviations (SDs) were calculated for 11 Fitbit-derived features: total sleep time (TST), bedtime, wake time, sleep efficiency, percentage of REM sleep, percentage of deep sleep, percentage of time spent awake, total daily steps, sedentary minutes, very active minutes, and average heart rate. Of note, the day-to-day variability in average heart rate does not represent conventional beat-to-beat HRV.

### Statistical Analysis

All analyses were conducted in R (version 4.4); mixed-effects models were fit using the lme4 and lmerTest packages. Bedtime and wake time were expressed as fractional hours relative to midnight, with times before midnight coded as negative, to facilitate linear modeling of sleep timing. Included participants were compared with those who had mood data but were not included using Welch’s t tests, Cohen’s d for continuous variables and Fisher’s exact tests with Cramér’s V for categorical variables (Table 1).

**Table 1.** Participants included vs. not included in mixed-effects models.

| **Characteristic** | **Included (n = 218)** | **Not included (n = 144)** | **p** | **Effect size** |
|---|---|---|---|---|
| **Age, years** | 41.6 (13.3) | 40.3 (13.9) | .401 | d = 0.09 |
| **Sex at birth** |  |  | .506 | V = 0.04 |
| Female | 141 (64.7%) | 88 (61.1%) |  |  |
| Male | 77 (35.3%) | 56 (38.9%) |  |  |
| **Race** |  |  | .187 | V = 0.11 |
| Asian | 9 (4.1%) | 8 (5.6%) |  |  |
| Black or African American | 18 (8.3%) | 20 (13.9%) |  |  |
| Latino/a/e | 9 (4.1%) | 9 (6.2%) |  |  |
| White | 182 (83.5%) | 107 (74.3%) |  |  |
| **Ethnicity** |  |  | 1.000 | V = 0.00 |
| Hispanic | 21 (9.6%) | 14 (9.7%) |  |  |
| Non-Hispanic | 197 (90.4%) | 130 (90.3%) |  |  |
| **Education** |  |  | .885 | V = 0.08 |
| Grade 7 to 12 (without graduating high school) | 3 (1.4%) | 1 (0.7%) |  |  |
| Graduated high school or high school equivalent | 10 (4.6%) | 9 (6.2%) |  |  |
| Part college | 49 (22.5%) | 29 (20.1%) |  |  |
| Graduated 2-year college | 21 (9.6%) | 17 (11.8%) |  |  |
| Graduated 4-year college | 65 (29.8%) | 41 (28.5%) |  |  |
| Part graduate/professional school | 19 (8.7%) | 9 (6.2%) |  |  |
| Completed graduate/professional school | 51 (23.4%) | 38 (26.4%) |  |  |
| **Antipsychotic use, baseline** |  |  | .909 | V = 0.01 |
| No | 71 (32.6%) | 46 (31.9%) |  |  |
| Yes | 147 (67.4%) | 98 (68.1%) |  |  |
| **Lithium use, baseline** |  |  | .727 | V = 0.02 |
| No | 150 (68.8%) | 102 (70.8%) |  |  |
| Yes | 68 (31.2%) | 42 (29.2%) |  |  |
| **Mood assessments completed** | 9.2 (7.4) | 6.4 (5.8) | <.001 | d = 0.41 |
| **PHQ-9, mean across assessments** | 7.8 (5.9) | 7.4 (5.4) | .530 | d = 0.07 |
| **PHQ-9, first assessment** | 7.8 (6.4) | 7.6 (5.9) | .678 | d = 0.04 |
| **PMQ-9, mean across assessments** | 5.3 (4.6) | 5.3 (4.6) | .973 | d = 0.00 |
| **PMQ-9, first assessment** | 5.4 (5.0) | 5.3 (5.1) | .799 | d = 0.03 |

Values are mean (SD) or n (%). p: Welch's t-test (continuous) or Fisher's exact test (categorical), unadjusted. Effect size: Cohen's d, included minus not included (continuous), or Cramér's V (categorical). Mood scores use all of a participant's assessments.

Between-person correlations were calculated using participant-level means, whereas within-person correlations used person-mean-centered deviations. Separate correlations examined the 14-day mean and SD of each Fitbit feature. Correlation p values were not adjusted for multiple comparisons. To separate between-person from within-person associations, each feature’s 14-day mean and SD were decomposed into a between-person component, representing the participant’s average across assessments in that model’s analytic sample, and a within-person component, representing each occasion’s deviation from that participant’s average.

Each model included four Fitbit terms (the between- and within-person components of the 14-day mean and SD) as fixed effects and a participant-level random intercept to account for the nonindependence of repeated assessments within individuals. Within-person terms estimate whether a participant’s mood differed when their Fitbit feature was higher or lower than their own usual level; between-person terms estimate whether participants with higher or lower average levels differed. For the SD terms, within-person effects estimate whether mood differed when day-to-day variability within a 14-day window was higher or lower than that participant’s average variability across their observation windows.

Models adjusted for age at baseline, sex at birth (reference category: male), and baseline antipsychotic and lithium use (on/off). Models were estimated using maximum likelihood, and fixed effects were tested using Satterthwaite-approximated degrees of freedom. Each model fits the complete cases for its outcome and feature. To allow comparison across features, coefficients were standardized after fitting as β = b × SD(predictor) / SD(outcome), with both SDs taken from the model’s analytic sample. Because each model included one Fitbit feature at a time, estimates represent feature-specific associations and are not adjusted for other features. P values for the Fitbit terms were adjusted for multiple comparisons using the Benjamini–Hochberg false discovery rate procedure. Statistical significance was evaluated at an adjusted p ≤ .05.

Because the PHQ-9 and PMQ-9 each include an item assessing sleep, associations between Fitbit sleep features and mood scores could partly reflect overlapping item content. All 22 models were refit with the outcome replaced by the total score excluding the sleep item (PHQ-9 item 3; PMQ-9 item 1), using the same model specification, covariates, analytic samples, and multiple-comparison adjustment. Because the full and reduced scores are on different scales, results were compared using standardized coefficients and statistical significance before and after adjustment.

## Results

### Sample Characteristics

Descriptive statistics for the analytic sample are shown in Table 1. Included participants did not differ from the 144 excluded participants on demographic characteristics, baseline medication use, or mood symptom severity, but completed more mood assessments (mean 9.2 vs. 6.4; d = 0.41). Participants contributed an average of 6.6 (SD = 6.3) mood-Fitbit observations (Supplemental Table 3), with an average of 12.4 (SD = 1.9) nights of sleep data per 14-day window. Descriptive statistics for Fitbit-derived features are presented in Supplemental Table 4. PHQ-9 scores were ≥ 10 in 35% of windows and for 51% of participants; PMQ-9 scores were ≥ 10 in 17% of windows and for 37% of participants (Supplemental Table 5).

### Between- and Within-Person Correlations

Unadjusted correlations are presented in Table 2 (Supplemental Figure 1 and 2). At the between-person level, higher average PHQ-9 scores were associated with earlier wake time, lower REM sleep percentage, and fewer total steps; with greater variability in sleep duration, bedtime, wake time, sleep efficiency, REM and deep sleep percentage, sedentary minutes, and average heart rate; and with lower variability in total steps and very active minutes. At the within-person level, higher-than-usual PHQ-9 scores were associated with fewer total steps, more sedentary minutes, fewer very active minutes, lower average heart rate, and lower variability in total steps. For (hypo)manic symptoms, higher average PMQ-9 scores were associated with lower REM sleep percentage and greater variability in sleep efficiency and average heart rate. At the within-person level, higher-than-usual PMQ-9 scores were associated with shorter sleep duration, earlier wake time, greater sleep efficiency, more total steps, fewer sedentary minutes, more very active minutes, higher average heart rate, and greater variability in sleep efficiency, percentage of time awake, and very active minutes.

**Table 2.**
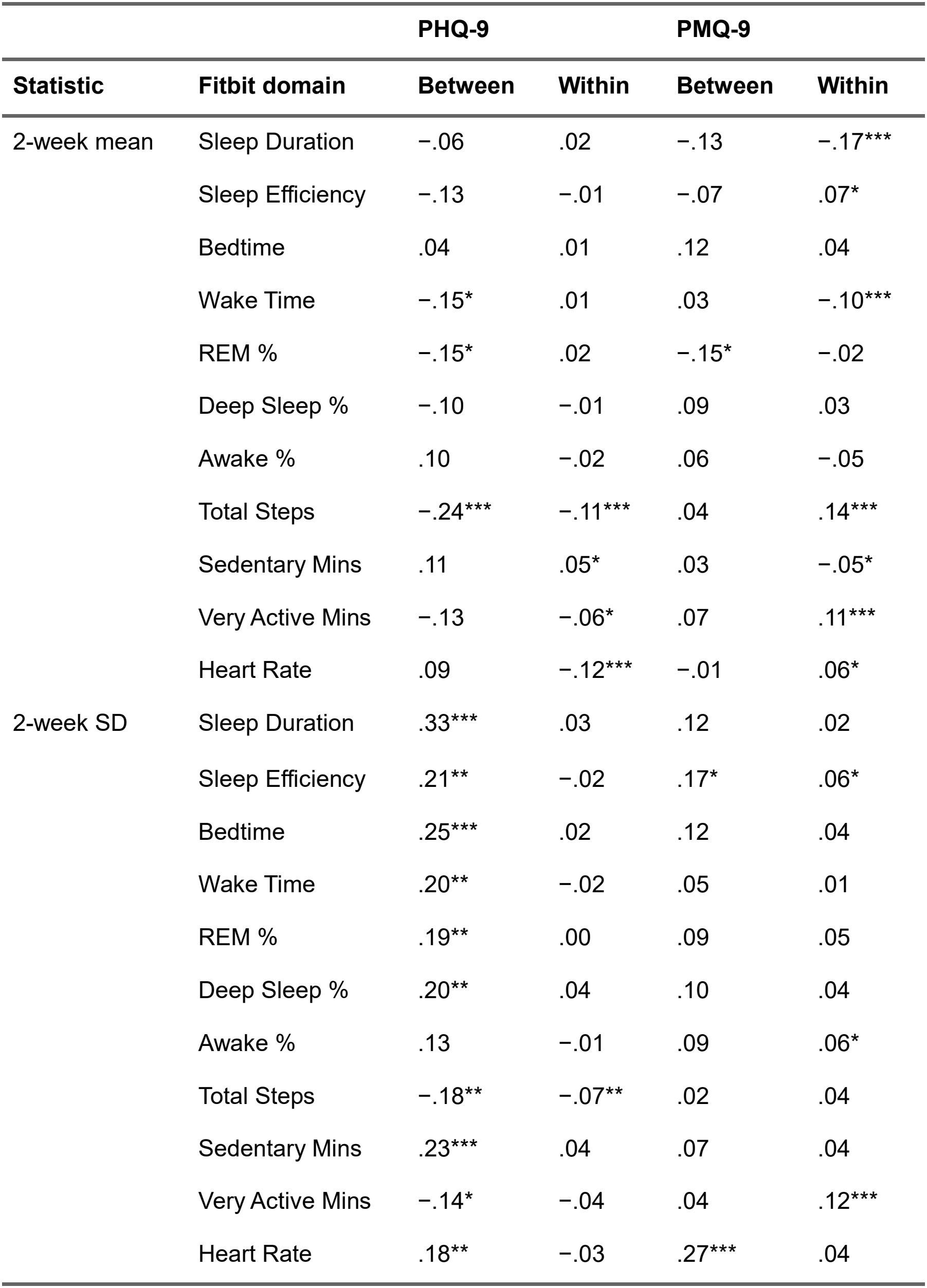
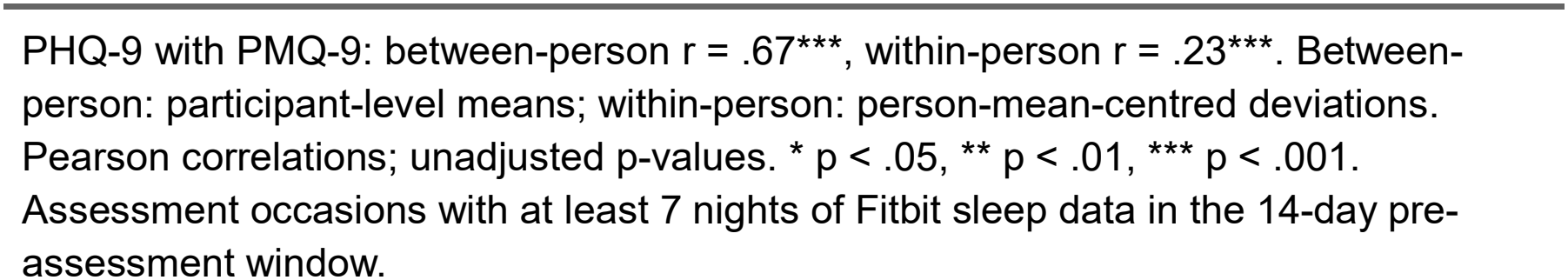
Zero-order correlations of PHQ-9 and PMQ-9 with 2-week Fitbit feature summaries.

|  |  | **PHQ-9** |  | **PMQ-9** |  |
| **Statistic** | **Fitbit domain** | **Between** | **Within** | **Between** | **Within** |
|---|---|---|---|---|---|
| 2-week mean | Sleep Duration | −.06 | .02 | −.13 | −.17*** |
|  | Sleep Efficiency | −.13 | −.01 | −.07 | .07* |
|  | Bedtime | .04 | .01 | .12 | .04 |
|  | Wake Time | −.15* | .01 | .03 | −.10*** |
|  | REM % | −.15* | .02 | −.15* | −.02 |
|  | Deep Sleep % | −.10 | −.01 | .09 | .03 |
|  | Awake % | .10 | −.02 | .06 | −.05 |
|  | Total Steps | −.24*** | −.11*** | .04 | .14*** |
|  | Sedentary Mins | .11 | .05* | .03 | −.05* |
|  | Very Active Mins | −.13 | −.06* | .07 | .11*** |
|  | Heart Rate | .09 | −.12*** | −.01 | .06* |
| 2-week SD | Sleep Duration | .33*** | .03 | .12 | .02 |
|  | Sleep Efficiency | .21** | −.02 | .17* | .06* |
|  | Bedtime | .25*** | .02 | .12 | .04 |
|  | Wake Time | .20** | −.02 | .05 | .01 |
|  | REM % | .19** | .00 | .09 | .05 |
|  | Deep Sleep % | .20** | .04 | .10 | .04 |
|  | Awake % | .13 | −.01 | .09 | .06* |
|  | Total Steps | −.18** | −.07** | .02 | .04 |
|  | Sedentary Mins | .23*** | .04 | .07 | .04 |
|  | Very Active Mins | −.14* | −.04 | .04 | .12*** |
|  | Heart Rate | .18** | −.03 | .27*** | .04 |

PHQ-9 with PMQ-9: between-person r = .67\*\*\*, within-person r = .23\*\*\*. Between-person: participant-level means; within-person: person-mean-centred deviations. Pearson correlations; unadjusted p-values. \* p < .05, \*\* p < .01, \*\*\* p < .001. Assessment occasions with at least 7 nights of Fitbit sleep data in the 14-day pre-assessment window.

### Longitudinal Mixed-Effects Models

Longitudinal models for depressive and (hypo)manic symptom severity are presented in Figure 2 and Table 3. All associations described as significant survived Benjamini–Hochberg false discovery rate correction.

**Figure 2.**
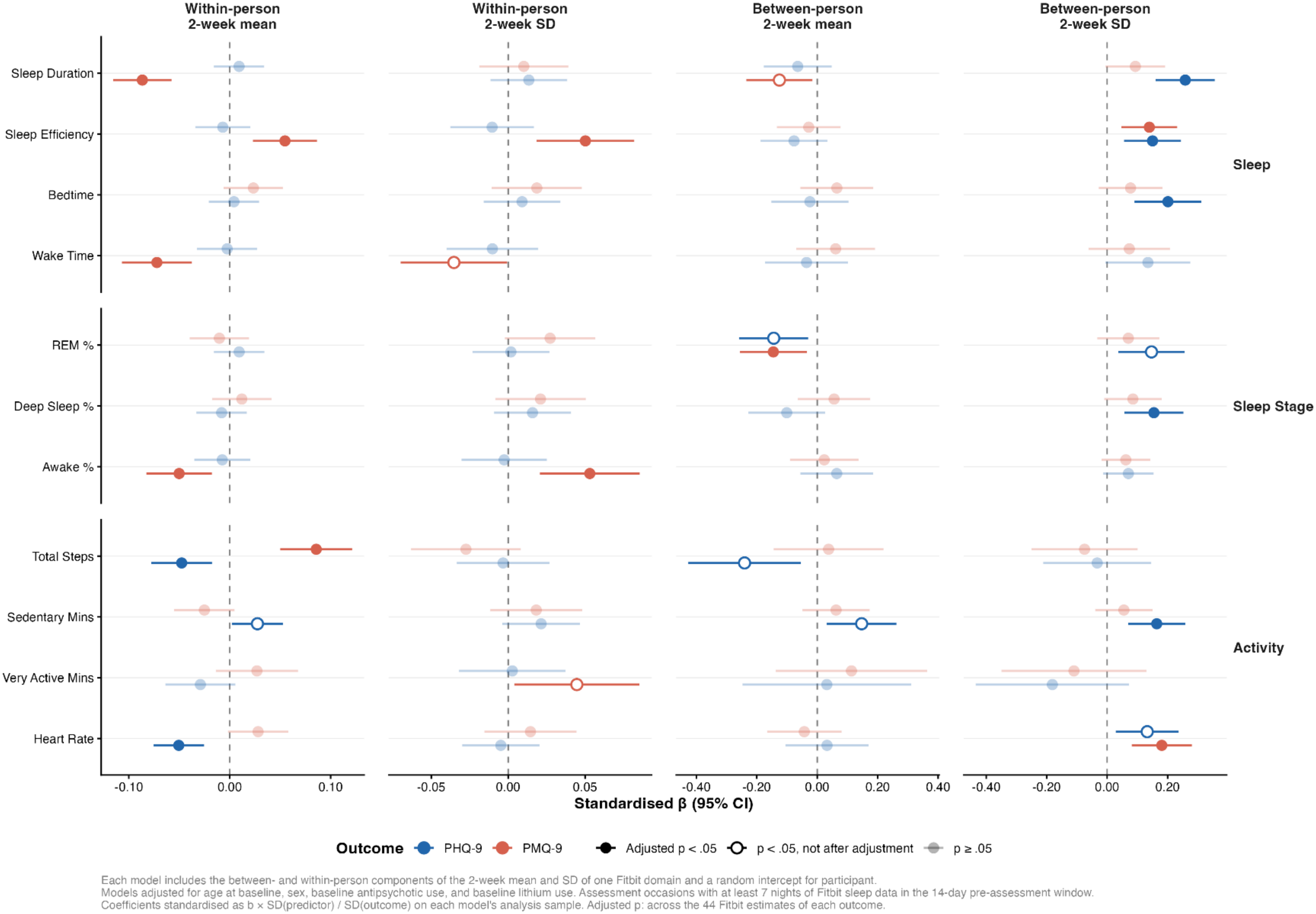
**Forest Plots of Longitudinal Mixed-Effects Models**

**Table 3.** Within- and between-person associations of 2-week Fitbit features with PHQ-9 and PMQ-9.

|  |  |  | **Within-person** |  |  | **Between-person** |  |  |
| **Outcome** | **Fitbit domain** | **Predictor** | **β (95% CI)** | **p** | **Adjusted p** | **β (95% CI)** | **p** | **Adjusted p** |
|---|---|---|---|---|---|---|---|---|
| PHQ-9 | Sleep Duration | 2-week mean | 0.01 (−0.02, 0.03) | .465 | .751 | −0.06 (−0.18, 0.05) | .261 | .521 |
|  |  | 2-week SD | 0.01 (−0.01, 0.04) | .290 | .539 | **0.26 (0.16, 0.36)** | **<.001** | **<.001** |
|  | Sleep Efficiency | 2-week mean | −0.01 (−0.03, 0.02) | .619 | .826 | −0.08 (−0.19, 0.03) | .176 | .386 |
|  |  | 2-week SD | −0.01 (−0.04, 0.02) | .452 | .751 | **0.15 (0.06, 0.24)** | **.002** | **.013** |
|  | Bedtime | 2-week mean | 0.00 (−0.02, 0.03) | .742 | .859 | −0.02 (−0.15, 0.10) | .709 | .854 |
|  |  | 2-week SD | 0.01 (−0.02, 0.03) | .478 | .751 | **0.20 (0.09, 0.31)** | **<.001** | **.006** |
|  | Wake Time | 2-week mean | 0.00 (−0.03, 0.03) | .869 | .890 | −0.04 (−0.17, 0.10) | .614 | .826 |
|  |  | 2-week SD | −0.01 (−0.04, 0.02) | .501 | .760 | 0.13 (−0.01, 0.27) | .061 | .191 |
|  | REM % | 2-week mean | 0.01 (−0.02, 0.03) | .462 | .751 | −0.14 (−0.26, −0.03) | .014 | .052 |
|  |  | 2-week SD | 0.00 (−0.02, 0.03) | .890 | .890 | 0.15 (0.04, 0.26) | .009 | .052 |
|  | Deep Sleep % | 2-week mean | −0.01 (−0.03, 0.02) | .529 | .776 | −0.10 (−0.23, 0.03) | .121 | .296 |
|  |  | 2-week SD | 0.02 (−0.01, 0.04) | .214 | .449 | **0.15 (0.06, 0.25)** | **.002** | **.013** |
|  | Awake % | 2-week mean | −0.01 (−0.04, 0.02) | .600 | .826 | 0.06 (−0.06, 0.18) | .294 | .539 |
|  |  | 2-week SD | 0.00 (−0.03, 0.03) | .854 | .890 | 0.07 (−0.01, 0.15) | .100 | .259 |
|  | Total Steps | 2-week mean | **−0.05 (−0.08, −0.02)** | **.002** | **.013** | −0.24 (−0.43, −0.05) | .012 | .052 |
|  |  | 2-week SD | 0.00 (−0.03, 0.03) | .829 | .890 | −0.03 (−0.21, 0.15) | .718 | .854 |
|  | Sedentary Mins | 2-week mean | 0.03 (0.00, 0.05) | .033 | .113 | 0.15 (0.03, 0.26) | .013 | .052 |
|  |  | 2-week SD | 0.02 (0.00, 0.05) | .097 | .259 | **0.16 (0.07, 0.26)** | **<.001** | **.009** |
|  | Very Active Mins | 2-week mean | −0.03 (−0.06, 0.01) | .100 | .259 | 0.03 (−0.25, 0.31) | .824 | .890 |
|  |  | 2-week SD | 0.00 (−0.03, 0.04) | .879 | .890 | −0.18 (−0.43, 0.07) | .162 | .376 |
|  | Heart Rate | 2-week mean | **−0.05 (−0.08, −0.03)** | **<.001** | **.002** | 0.03 (−0.11, 0.17) | .645 | .835 |
|  |  | 2-week SD | 0.00 (−0.03, 0.02) | .709 | .854 | 0.13 (0.03, 0.24) | .013 | .052 |
| PMQ-9 | Sleep Duration | 2-week mean | **−0.09 (−0.12, −0.06)** | **<.001** | **<.001** | −0.13 (−0.23, −0.02) | .026 | .103 |
|  |  | 2-week SD | 0.01 (−0.02, 0.04) | .491 | .533 | 0.09 (−0.01, 0.19) | .064 | .190 |
|  | Sleep Efficiency | 2-week mean | **0.05 (0.02, 0.09)** | **<.001** | **.006** | −0.03 (−0.13, 0.08) | .601 | .630 |
|  |  | 2-week SD | **0.05 (0.02, 0.08)** | **.002** | **.012** | **0.14 (0.05, 0.23)** | **.003** | **.016** |
|  | Bedtime | 2-week mean | 0.02 (−0.01, 0.05) | .117 | .271 | 0.06 (−0.06, 0.19) | .293 | .416 |
|  |  | 2-week SD | 0.02 (−0.01, 0.05) | .213 | .360 | 0.08 (−0.03, 0.18) | .150 | .301 |
|  | Wake Time | 2-week mean | **−0.07 (−0.11, −0.04)** | **<.001** | **<.001** | 0.06 (−0.07, 0.19) | .360 | .461 |
|  |  | 2-week SD | −0.04 (−0.07, 0.00) | .046 | .156 | 0.07 (−0.06, 0.21) | .287 | .416 |
|  | REM % | 2-week mean | −0.01 (−0.04, 0.02) | .494 | .533 | **−0.15 (−0.26, −0.03)** | **.011** | **.048** |
|  |  | 2-week SD | 0.03 (0.00, 0.06) | .069 | .190 | 0.07 (−0.03, 0.17) | .182 | .333 |
|  | Deep Sleep % | 2-week mean | 0.01 (−0.02, 0.04) | .424 | .491 | 0.06 (−0.06, 0.18) | .362 | .461 |
|  |  | 2-week SD | 0.02 (−0.01, 0.05) | .162 | .310 | 0.09 (−0.01, 0.18) | .079 | .205 |
|  | Awake % | 2-week mean | **−0.05 (−0.08, −0.02)** | **.003** | **.014** | 0.02 (−0.09, 0.14) | .690 | .690 |
|  |  | 2-week SD | **0.05 (0.02, 0.09)** | **.001** | **.010** | 0.06 (−0.02, 0.14) | .135 | .283 |
|  | Total Steps | 2-week mean | **0.09 (0.05, 0.12)** | **<.001** | **<.001** | 0.04 (−0.14, 0.22) | .686 | .690 |
|  |  | 2-week SD | −0.03 (−0.06, 0.01) | .131 | .283 | −0.07 (−0.25, 0.10) | .405 | .481 |
|  | Sedentary Mins | 2-week mean | −0.03 (−0.05, 0.00) | .100 | .244 | 0.06 (−0.05, 0.17) | .273 | .414 |
|  |  | 2-week SD | 0.02 (−0.01, 0.05) | .231 | .377 | 0.06 (−0.04, 0.15) | .254 | .400 |
|  | Very Active Mins | 2-week mean | 0.03 (−0.01, 0.07) | .194 | .341 | 0.11 (−0.14, 0.36) | .377 | .461 |
|  |  | 2-week SD | 0.04 (0.00, 0.09) | .032 | .116 | −0.11 (−0.35, 0.13) | .370 | .461 |
|  | Heart Rate | 2-week mean | 0.03 (0.00, 0.06) | .066 | .190 | −0.04 (−0.17, 0.08) | .496 | .533 |
|  |  | 2-week SD | 0.01 (−0.02, 0.04) | .342 | .461 | **0.18 (0.08, 0.28)** | **<.001** | **.005** |

Standardized coefficients (95% CI) from 22 linear mixed-effects models (1391–1407 assessment occasions per model), each with a random intercept for participant. Between-person: the participant's mean of the feature across their assessments. Within-person: the assessment's deviation from that mean. Models adjusted for age at baseline, sex, baseline antipsychotic use, and baseline lithium use. Assessment occasions with at least 7 nights of Fitbit sleep data in the 14-day pre-assessment window. Adjusted p: Benjamini–Hochberg, across the 44 Fitbit estimates of each outcome. Bold: adjusted p < .05.

#### Depressive symptom severity

##### Sleep features

At the between-person level, greater participant-average variability in sleep duration, sleep efficiency, bedtime, and deep sleep percentage was associated with higher PHQ-9 scores. A 30-minute higher participant-average SD of sleep duration was associated with a 1.52-point higher PHQ-9 score (95% CI [0.94, 2.09]; standardized β = 0.26). One-percentage-point higher participant-average SDs of sleep efficiency and deep sleep percentage were associated with 0.81-point (95% CI [0.30, 1.32]; β = 0.15) and 1.17-point (95% CI [0.43, 1.91]; β = 0.15) higher PHQ-9 scores, respectively. Greater bedtime variability was also associated with higher PHQ-9 scores (β = 0.20, 95% CI [0.09, 0.31]). No within-person sleep associations were significant.

##### Physical activity and heart rate

A 30-minute higher participant-average SD of sedentary time was associated with a 0.87-point higher PHQ-9 score (95% CI [0.37, 1.37]; β = 0.16). At the within-person level, higher-than-usual step counts (B = −0.21 per 1,000 steps, 95% CI [−0.34, −0.08]; β = −0.05) and average heart rate (B = −0.13 per beat per minute, 95% CI [−0.20, −0.07]; β = −0.05) were associated with lower PHQ-9 scores. No other activity or heart rate associations were significant.

#### (Hypo)manic symptom severity

##### Sleep features

At the between-person level, greater participant-average variability in sleep efficiency and lower participant-average REM sleep percentage were associated with higher PMQ-9 scores. A one-percentage-point higher participant-average SD of sleep efficiency was associated with a 0.64-point higher PMQ-9 score (95% CI [0.22, 1.06]; standardized β = 0.14), and each one-percentage-point higher mean REM sleep percentage with a 0.22-point lower score (B = −0.22, 95% CI [−0.38, −0.05]; β = −0.15).

At the within-person level, shorter-than-usual sleep duration, higher sleep efficiency, earlier wake time, and a lower percentage of time awake were associated with higher PMQ-9 scores. Each hour of sleep above a participant’s own average was associated with a 0.81-point lower PMQ-9 score (B = −0.81, 95% CI [−1.08, −0.54]; β = −0.09), and each percentage point of sleep efficiency above their average with a 0.19-point higher score (95% CI [0.08, 0.30]; β = 0.05).

Later-than-usual wake time (β = −0.07, 95% CI [−0.11, −0.04]) and a higher-than-usual percentage of time awake (B = −0.12, 95% CI [−0.19, −0.04]; β = −0.05) were associated with lower PMQ-9 scores. Greater-than-usual variability in sleep efficiency (B = 0.17 per percentage point of SD, 95% CI [0.06, 0.28]; β = 0.05) and percentage of time awake (B = 0.13, 95% CI [0.05, 0.20]; β = 0.05) was also associated with higher PMQ-9 scores.

##### Physical activity and heart rate

At the between-person level, a one-beat-per-minute higher participant-average SD of daily average heart rate was associated with a 0.94-point higher PMQ-9 score (95% CI [0.42, 1.46]; β = 0.18). At the within-person level, each additional 1,000 steps above a participant’s own average were associated with a 0.31-point higher PMQ-9 score (95% CI [0.18, 0.43]; β = 0.09). No other activity or heart rate associations were significant.

##### Sensitivity Analysis Excluding Sleep Items

Excluding the sleep items from the PHQ-9 (item 3) and PMQ-9 (item 1) yielded results consistent with the primary analyses (maximum absolute change in β = 0.017). All significant within-person associations remained significant. At the between-person level, greater variability in REM sleep percentage became significantly associated with depressive symptom severity (adjusted p = .033), whereas the association between lower mean REM sleep percentage and greater (hypo)manic symptom severity no longer survived correction (adjusted p = .098). All other significance conclusions were unchanged (Supplementary Table 6).

## Discussion

The present study examined associations between wearable-derived sleep, physical activity, and heart rate features and mood symptom severity in a large longitudinal cohort of individuals with BD-I, distinguishing mean levels from day-to-day variability and between-person differences from within-person deviations. This distinction is important because between-person associations do not necessarily reflect the processes that occur within individuals over time and can lead to different conclusions when examined separately(Curran & Bauer, 2011; Wang & Maxwell, 2015). Higher depressive symptom severity was associated primarily with between-person differences in sleep and sedentary-behavior variability, whereas within-person increases in step count and average heart rate were associated with lower depressive symptom severity. (Hypo)manic symptom severity was associated mainly with within-person differences in sleep and activity, alongside between-person associations involving sleep efficiency variability, REM sleep, and variability in daily average heart rate.

### Sleep and depressive symptoms

Sleep variability showed the most consistent associations with depressive symptom severity: individuals with more variable sleep duration, bedtime, sleep efficiency, and deep-sleep percentage had higher PHQ-9 scores, whereas mean sleep characteristics were not significantly associated. This pattern suggests that inconsistency in sleep duration, timing, and continuity may be relevant to depressive symptom burden beyond average sleep duration(Bei et al., 2016; Marchetti et al., 2025). Individuals with depression, particularly those with BD, may experience insomnia, hypersomnia, or both(Soehner et al., 2014), and averaging across two weeks may obscure this inconsistency. However, the within-window SD cannot distinguish alternating short and long nights from gradual changes or isolated extreme nights.

These associations were observed only between persons; occasions when an individual’s sleep was more variable than usual were not associated with higher depressive symptoms. Prior work suggests that sleep–mood associations can differ across levels of analysis. For example, in a large prospective study of 2,115 medical interns, greater wearable-derived variability in total sleep time and wake time was associated with higher depressive symptom severity (Fang et al., 2021). Similarly, in a prospective cohort of individuals with BD, greater actigraphy-derived variability in total sleep time was associated with increased risk of subsequent mood episode relapse, particularly depressive episodes(Esaki et al., 2023). Sleep variability may therefore characterize depressive symptom burden without tracking short-term change within individuals at the two-week timescale examined here, which limits its interpretation as a marker of worsening depression. Greater between-person variability in REM percentage also became associated with depressive symptoms after the PHQ-9 sleep item was removed; because this emerged only in sensitivity analyses, it should be interpreted cautiously.

### Sleep and (hypo)manic symptoms

In contrast, shorter-than-usual sleep duration, higher sleep efficiency, earlier wake time, and a lower percentage of time awake were associated with higher (hypo)manic symptoms within individuals. This association is consistent with the clinical presentation of reduced sleep during (hypo)mania, although wearable-derived sleep duration alone cannot establish reduced need for sleep, which also involves perceived restoration and daytime functioning despite less sleep(Association, 2013). This combination may reflect shorter but more consolidated sleep, although higher efficiency need not indicate better sleep: a shorter detected sleep interval, or misclassification of quiet wakefulness as sleep, could produce the same pattern. Because efficiency and time awake are closely related, they should be interpreted as a single pattern rather than as independent findings. The higher sleep efficiency observed here differs from some prior research reporting lower efficiency during manic or mixed episodes(Marchetti et al., 2025). This discrepancy may reflect our dimensional, naturalistic design, in which only 17% of windows had PMQ-9 scores ≥ 10, rather than comparisons of acute episodes with controls.

Greater-than-usual variability in sleep efficiency and time awake was also associated with higher PMQ-9 scores; this is not contradictory, as a window can contain more efficient sleep on average while differing more across nights.

Lower participant-average REM percentage was associated with higher (hypo)manic symptoms, but this between-person association did not survive correction after the PMQ-9 sleep item was removed, despite minimal change in its standardized estimate. Given the limited accuracy of wearable-derived sleep staging(Wüthrich et al., 2022), and because shorter sleep duration and medication effects may also influence sleep composition, this finding should be considered hypothesis-generating.

### Physical activity and heart rate

Step counts showed opposing within-person associations: lower-than-usual steps accompanied higher depressive symptoms, and higher-than-usual steps accompanied higher (hypo)manic symptoms, consistent with reduced behavioral engagement during depression and increased activity during (hypo)mania. Research using actigraphy has demonstrated lower physical activity among individuals with depressive disorders, including those with BD, compared with healthy controls(Panchal et al., 2022). A systematic review of actigraphy studies in BD identified disruptions in rest-activity patterns across mood states(Rykov et al., 2021). However, step counts also reflect exercise, work, and daily routines, so increased activity should not be interpreted as improvement without considering the accompanying symptom profile. Greater variability in sedentary minutes additionally characterized individuals with higher depressive symptoms, although other sedentary and very-active measures did not survive correction.

Lower-than-usual mean heart rate was associated with higher depressive symptoms. Prior digital phenotyping studies have linked heart rate dynamics to depression, although the specific patterns have differed across features and measurement periods. Greater variation in nighttime heart rate was associated with greater depressive symptom severity in a cross-sectional study using Fitbit data(Rykov et al., 2021). Similarly, in a two-year longitudinal study of individuals with recurrent major depressive disorder, lower variation in heart rate during daytime resting periods and higher mean resting heart rate at night were associated with greater depressive symptoms(Siddi et al., 2023). Our finding extends this work to overall daily heart rate, but it may reflect accompanying reductions in activity rather than a specific cardiovascular signature, and mean daily heart rate should not be equated with resting or nighttime heart rate. For (hypo)manic symptoms, individuals with greater day-to-day variability in average heart rate reported higher symptom severity. As a between-person association, it does not indicate that heart rate becomes more variable as an individual’s symptoms rise, and it may reflect differences in activity, sleep, stress, physical health, or medication not fully captured by our covariates.

### Implications for wearable-based monitoring

Excluding questionnaire sleep items minimally changed standardized coefficients, suggesting that overlapping item content did not account for the sleep associations. Within-person associations were small; larger between-person associations characterized differences in symptom burden rather than changes within individuals. Thus, neither set of findings establishes these features as standalone indicators for individualized monitoring. Emerging studies suggest that longitudinal Fitbit data and personalized machine-learning approaches may help detect mood symptoms(Lipschitz et al., 2025). Future studies should test whether integrating wearable features with individualized baselines and clinical information improves detection, whether features precede symptom changes, and how associations vary across individuals.

### Strengths and limitations

Strengths include a relatively large BD-I sample, repeated assessment of both symptom dimensions, naturalistic wearable monitoring, separation of within- and between-person components of both means and variability, adjustment for lithium and antipsychotic use, false discovery rate correction, and sensitivity analyses. Several limitations should be noted. First, symptoms were assessed at the end of each observation window, and the PHQ-9 (two-week) and PMQ-9 (one-week) recall periods overlap with it, so temporal precedence and causality cannot be established. Second, incomplete mood and wearable data reduced the analytic sample; although included and excluded participants differed only in the number of mood assessments, unmeasured selection and symptom-related missingness may bias estimates, and applying the sleep-coverage criterion to all models may have excluded windows with adequate activity or heart rate data. Third, consumer-wearable estimates are indirect. Studies comparing consumer wrist-worn devices with polysomnography have demonstrated variable accuracy, particularly for sleep architecture[36]. Similarly, systematic reviews of commercial wearable devices have identified differences in measurement validity across outcomes and devices, including heart rate(Fuller et al., 2020). Fourth, self-reported symptoms may be affected by reduced insight during (hypo)mania. Fifth, residual confounding by medication dose and changes, physical health, sleep disorders, substance use, and context is possible. Finally, feature-specific models do not establish which features contribute independent information, and within-person estimates are averages that may not hold for every participant.

## Conclusions

A subset of wearable-derived sleep, physical activity, and heart rate features showed modest associations with depressive and (hypo)manic symptom severity in individuals with BD-I. Sleep variability characterized individuals with greater depressive symptom burden, whereas shorter-than-usual sleep and greater activity accompanied higher (hypo)manic symptoms within individuals; most findings persisted after removing questionnaire sleep items. Distinguishing average levels from variability, and between-person differences from within-person deviations, is essential for determining whether wearable features characterize symptom burden or track symptom change. Prospective, person-specific validation is needed before these features can inform clinical monitoring.

## Data Availability

Data used in the preparation of this article were obtained from the BD2-sponsored Integrated Network Study [Dataset Version: 1]. For up-to-date information on the study, visit bipolardiscoveries.org. All data produced in the present work are available upon reasonable request at bipolardiscoveries.org.

https://www.bipolardiscoveries.org/our-work/data-release/

## Acknowledgements

The authors acknowledge the efforts of the BD^2^ Integrated Network Consortium members. The full list of current BD^2^ Integrated Network Consortium members is available here: https://www.bipolardiscoveries.org/consortiummembers/]. For up-to-date information on the BD^2^ Integrated Network study, visit bipolardiscoveries.org.

Data used in the preparation of this article were obtained from the BD2-sponsored Integrated Network Study [Dataset Version: 1]. For up-to-date information on the study, visit bipolardiscoveries.org.

This research was funded in whole or in part by Breakthrough Discoveries for thriving with Bipolar Disorder (http://ror.org/00z5dw933). For the purpose of open access, the author has applied a CC BY 4.0 public copyright license to all Author Accepted Manuscripts arising from this submission.

## Declaration of generative AI and AI-assisted technologies in the manuscript preparation process

During the preparation of this work the author(s) used the University of Michigan closed instance of GPT-6.1 Sol to assist with language editing and reducing word count and for summarizing content to write the abstract and highlights. After using this tool, the authors reviewed and edited the content and take full responsibility for the content of the published article.

## Credit Authorship Statement

SHS: Conceptualization, Methodology, Software, Validation, Formal Analysis, Investigation, Resources, Data Curation, Writing – original draft, Supervision, Project Administration, Funding Acquisition

AKY: Conceptualization, Methodology, Software, Validation, Formal Analysis, Investigation, Resources, Data Curation, Writing – Original Draft, Visualization

JD: Conceptualization, Writing – Original Draft

HMA: Investigation, Writing – Review & Editing, Funding Acquisition BB: Investigation, Writing – Review & Editing

AD: Investigation, Writing – Review & Editing

JGF: Investigation, Writing – Review & Editing, Funding Acquisition FSG: Investigation, Writing – Review & Editing, Funding Acquisition RG: Conceptualization, Investigation, Writing – Review & Editing JLK: Investigation, Writing – Review & Editing, Funding Acquisition FR: Investigation, Writing – Review & Editing

BS: Investigation, Writing – Review & Editing, Funding Acquisition BS: Investigation, Writing – Review & Editing

JML: Conceptualization, Investigation, Writing-Review & Editing, Funding Acquisition

All authors approve the final version of the manuscript.

