## Supplemental Table 1 for "Wearable-Derived Sleep, Activity, and Heart Rate Correlates of Depressive and Manic Symptom Severity in Bipolar I Disorder: Data from the BD^2^ Integrated Network"

**Supplemental Materials**

Supplemental Table 1. Participant and assessment-occasion counts

| **Level** | **Description** | **n (%)** |
| --- | --- | --- |
| Participants | With ≥1 mood assessment (PHQ-9 or PMQ-9) | 362 (100.0%) |
|  | With any Fitbit data | 260 (71.8%) |
|  | With ≥1 Fitbit + PHQ-9 line-up | 241 (66.6%) |
|  | With ≥1 Fitbit + PMQ-9 line-up | 238 (65.7%) |
| Assessment occasions | All (PHQ-9 or PMQ-9) | 2938 (100.0%) |
|  | With PHQ-9 score | 2848 (96.9%) |
|  | With PMQ-9 score | 2858 (97.3%) |
|  | With any Fitbit data in 14-day window (line-up) | 1700 (57.9%) |
|  | Fitbit + PHQ-9 line-up | 1650 (56.2%) |
|  | Fitbit + PMQ-9 line-up | 1646 (56.0%) |
|  | Line-up with ≥7 nights of sleep data in window | 1446 (49.2%) |
|  | No Fitbit data in window | 1238 (42.1%) |

Notes. Percentages are of all participants with mood data or of all assessment occasions.

Supplemental Table 2. Variable-level missingness

| **Variable** | **All occasions: n observed** | **All occasions: missing** | **Line-ups: n observed** | **Line-ups: missing** | **≥7 nights: n observed** | **≥7 nights: missing** |
| --- | --- | --- | --- | --- | --- | --- |
| phq9_total_score | 2,848 | 90 (3.1%) | 1,650 | 50 (2.9%) | 1,407 | 39 (2.7%) |
| pmq9_total_score | 2,858 | 80 (2.7%) | 1,646 | 54 (3.2%) | 1,404 | 42 (2.9%) |
| mean_MinutesAsleep | 1,670 | 1268 (43.2%) | 1,670 | 30 (1.8%) | 1,446 | 0 (0.0%) |
| sd_MinutesAsleep | 1,621 | 1317 (44.8%) | 1,621 | 79 (4.6%) | 1,446 | 0 (0.0%) |
| mean_Bedtime | 1,670 | 1268 (43.2%) | 1,670 | 30 (1.8%) | 1,446 | 0 (0.0%) |
| sd_Bedtime | 1,621 | 1317 (44.8%) | 1,621 | 79 (4.6%) | 1,446 | 0 (0.0%) |
| mean_Waketime | 1,670 | 1268 (43.2%) | 1,670 | 30 (1.8%) | 1,446 | 0 (0.0%) |
| sd_Waketime | 1,621 | 1317 (44.8%) | 1,621 | 79 (4.6%) | 1,446 | 0 (0.0%) |
| mean_SleepEfficiency | 1,670 | 1268 (43.2%) | 1,670 | 30 (1.8%) | 1,446 | 0 (0.0%) |
| sd_SleepEfficiency | 1,621 | 1317 (44.8%) | 1,621 | 79 (4.6%) | 1,446 | 0 (0.0%) |
| mean_REMpercent | 1,636 | 1302 (44.3%) | 1,636 | 64 (3.8%) | 1,441 | 5 (0.3%) |
| sd_REMpercent | 1,597 | 1341 (45.6%) | 1,597 | 103 (6.1%) | 1,439 | 7 (0.5%) |
| mean_DeepSleeppercent | 1,636 | 1302 (44.3%) | 1,636 | 64 (3.8%) | 1,441 | 5 (0.3%) |
| sd_DeepSleeppercent | 1,597 | 1341 (45.6%) | 1,597 | 103 (6.1%) | 1,439 | 7 (0.5%) |
| mean_Awakepercent | 1,670 | 1268 (43.2%) | 1,670 | 30 (1.8%) | 1,446 | 0 (0.0%) |
| sd_Awakepercent | 1,621 | 1317 (44.8%) | 1,621 | 79 (4.6%) | 1,446 | 0 (0.0%) |
| mean_TotalSteps | 1,649 | 1289 (43.9%) | 1,649 | 51 (3.0%) | 1,435 | 11 (0.8%) |
| sd_TotalSteps | 1,615 | 1323 (45.0%) | 1,615 | 85 (5.0%) | 1,433 | 13 (0.9%) |
| mean_SedentaryMinutes | 1,649 | 1289 (43.9%) | 1,649 | 51 (3.0%) | 1,435 | 11 (0.8%) |
| sd_SedentaryMinutes | 1,615 | 1323 (45.0%) | 1,615 | 85 (5.0%) | 1,433 | 13 (0.9%) |
| mean_VeryActiveMinutes | 1,649 | 1289 (43.9%) | 1,649 | 51 (3.0%) | 1,435 | 11 (0.8%) |
| sd_VeryActiveMinutes | 1,615 | 1323 (45.0%) | 1,615 | 85 (5.0%) | 1,433 | 13 (0.9%) |
| mean_HeartRate | 1,649 | 1289 (43.9%) | 1,649 | 51 (3.0%) | 1,435 | 11 (0.8%) |
| sd_HeartRate | 1,615 | 1323 (45.0%) | 1,615 | 85 (5.0%) | 1,433 | 13 (0.9%) |

Note. Variable-level missingness across 2938 assessment occasions, 1700 Fitbit line-ups, and 1446 occasions with ≥7 nights of sleep data in the window (the model sample).

Supplemental Table 3. Fitbit Data Coverage for Included Participants

| **Measure** | **N** | **Mean (SD)** | **Median [IQR]** | **Range** |
| --- | --- | --- | --- | --- |
| Windows per participant | 218 | 6.6 (6.3) | 4 [2–10] | 1–30 |
| Windows with a PHQ-9 score per participant | 213 | 6.6 (6.3) | 4 [2–10] | 1–30 |
| Windows with a PMQ-9 score per participant | 214 | 6.6 (6.1) | 4 [2–10] | 1–26 |
| Nights of sleep data per window | 1,446 | 12.4 (1.9) | 13 [12–14] | 7–14 |
| Days of activity data per window | 1,446 | 12.1 (2.6) | 13 [11–14] | 0–14 |
| Nights of sleep data per participant, across their windows | 218 | 77.7 (75.3) | 48 [22–120] | 7–300 |

**Note.** Analytic sample: 218 participants and 1,446 assessment windows with ≥7 nights of Fitbit sleep data. N is the number of participants (or, for the per-window rows, windows) summarized in each row.

***Supplemental Table 4. Sample characteristics (N = 362 participants; 2938 assessment occasions). M (SD) [range].***

| Variable | M (SD) [Range] |
| --- | --- |
| PHQ-9 Score | 7.7 (5.7) [0.0–26.2] |
| PMQ-9 Score | 5.3 (4.6) [0.0–23.3] |
| Sleep Duration (min) | 405.5 (90.8) [66.8–628.1] |
| Sleep Efficiency (%) | 88.1 (3.0) [73.2–98.9] |
| Bedtime (hr from midnight) | -0.4 (1.9) [-8.9–5.8] |
| Wake Time (hr from midnight) | 6.1 (2.7) [-7.5–10.2] |
| REM (%) | 19.7 (4.1) [7.1–32.1] |
| Deep Sleep (%) | 16.9 (4.3) [1.7–31.1] |
| Awake (%) | 13.3 (4.4) [0.0–37.3] |
| Total Steps | 7335.1 (4289.6) [202.3–22438.3] |
| Sedentary Minutes | 919.4 (215.4) [496.0–1313.9] |
| Very Active Minutes | 16.6 (21.4) [0.0–138.8] |
| Heart Rate (bpm) | 78.6 (9.9) [53.9–103.4] |

***Supplemental Table 5. Analytic sample: scores at or above the clinical cutoff (PHQ-9 ≥ 10, PMQ-9 ≥ 10).***

| **Outcome** | **Level** | **Measure** | **Value** |
| --- | --- | --- | --- |
| PHQ-9 | Windows | Windows with a PHQ-9 score | 1407 |
|  |  | PHQ-9 ≥ 10 | 488 (34.7%) |
|  |  | PHQ-9 score, mean (SD) | 7.7 (6.5) |
|  | Participants | Participants with a PHQ-9 window | 213 |
|  |  | ≥ 1 window with PHQ-9 ≥ 10 | 109 (51.2%) |
| PMQ-9 | Windows | Windows with a PMQ-9 score | 1404 |
|  |  | PMQ-9 ≥ 10 | 245 (17.5%) |
|  |  | PMQ-9 score, mean (SD) | 5.1 (5.3) |
|  | Participants | Participants with a PMQ-9 window | 214 |
|  |  | ≥ 1 window with PMQ-9 ≥ 10 | 80 (37.4%) |

**Note.** *Window percentages are of windows with that score; participant percentages are of participants with at least one such window.*

Supplemental Table 6. Sensitivity analysis for within- and between-person estimates with and without the sleep item in the mood score.

|  | | | | **Full score** | | | **Without sleep item** | | |  |
| --- | --- | --- | --- | --- | --- | --- | --- | --- | --- | --- |
| **Outcome** | **Fitbit domain** | **Predictor** | **Component** | **β (95% CI)** | **p** | **Adjusted p** | **β (95% CI)** | **p** | **Adjusted p** | **Change** |
| PHQ-9 | Sleep Duration | 2-week mean | Within | 0.01 (−0.02, 0.03) | .465 | .751 | 0.02 (−0.01, 0.04) | .162 | .376 |  |
|  |  |  | Between | −0.06 (−0.18, 0.05) | .261 | .521 | −0.06 (−0.17, 0.06) | .335 | .603 |  |
|  |  | 2-week SD | Within | 0.01 (−0.01, 0.04) | .290 | .539 | 0.01 (−0.01, 0.04) | .406 | .638 |  |
|  |  |  | Between | 0.26 (0.16, 0.36) | <.001 | <.001 | 0.25 (0.16, 0.35) | <.001 | <.001 |  |
|  | Sleep Efficiency | 2-week mean | Within | −0.01 (−0.03, 0.02) | .619 | .826 | 0.00 (−0.03, 0.03) | .916 | .962 |  |
|  |  |  | Between | −0.08 (−0.19, 0.03) | .176 | .386 | −0.07 (−0.18, 0.04) | .196 | .416 |  |
|  |  | 2-week SD | Within | −0.01 (−0.04, 0.02) | .452 | .751 | −0.01 (−0.04, 0.02) | .397 | .638 |  |
|  |  |  | Between | 0.15 (0.06, 0.24) | .002 | .013 | 0.15 (0.06, 0.25) | .001 | .012 |  |
|  | Bedtime | 2-week mean | Within | 0.00 (−0.02, 0.03) | .742 | .859 | 0.00 (−0.03, 0.02) | .718 | .903 |  |
|  |  |  | Between | −0.02 (−0.15, 0.10) | .709 | .854 | −0.04 (−0.16, 0.09) | .567 | .805 |  |
|  |  | 2-week SD | Within | 0.01 (−0.02, 0.03) | .478 | .751 | 0.01 (−0.01, 0.04) | .348 | .603 |  |
|  |  |  | Between | 0.20 (0.09, 0.31) | <.001 | .006 | 0.19 (0.08, 0.30) | <.001 | .011 |  |
|  | Wake Time | 2-week mean | Within | 0.00 (−0.03, 0.03) | .869 | .890 | 0.00 (−0.03, 0.03) | .915 | .962 |  |
|  |  |  | Between | −0.04 (−0.17, 0.10) | .614 | .826 | −0.03 (−0.16, 0.11) | .707 | .903 |  |
|  |  | 2-week SD | Within | −0.01 (−0.04, 0.02) | .501 | .760 | −0.01 (−0.04, 0.02) | .524 | .768 |  |
|  |  |  | Between | 0.13 (−0.01, 0.27) | .061 | .191 | 0.13 (−0.01, 0.27) | .078 | .227 |  |
|  | REM % | 2-week mean | Within | 0.01 (−0.02, 0.03) | .462 | .751 | 0.01 (−0.01, 0.04) | .356 | .603 |  |
|  |  |  | Between | −0.14 (−0.26, −0.03) | .014 | .052 | −0.13 (−0.24, −0.02) | .026 | .097 |  |
|  |  | 2-week SD | Within | 0.00 (−0.02, 0.03) | .890 | .890 | 0.00 (−0.03, 0.02) | .869 | .962 |  |
|  |  |  | Between | 0.15 (0.04, 0.26) | .009 | .052 | 0.16 (0.05, 0.26) | .006 | .033 |  |
|  | Deep Sleep % | 2-week mean | Within | −0.01 (−0.03, 0.02) | .529 | .776 | −0.01 (−0.03, 0.02) | .631 | .868 |  |
|  |  |  | Between | −0.10 (−0.23, 0.03) | .121 | .296 | −0.10 (−0.22, 0.03) | .137 | .356 |  |
|  |  | 2-week SD | Within | 0.02 (−0.01, 0.04) | .214 | .449 | 0.01 (−0.01, 0.04) | .269 | .539 |  |
|  |  |  | Between | 0.15 (0.06, 0.25) | .002 | .013 | 0.15 (0.05, 0.25) | .003 | .019 |  |
|  | Awake % | 2-week mean | Within | −0.01 (−0.04, 0.02) | .600 | .826 | −0.01 (−0.04, 0.02) | .453 | .688 |  |
|  |  |  | Between | 0.06 (−0.06, 0.18) | .294 | .539 | 0.06 (−0.06, 0.18) | .296 | .567 |  |
|  |  | 2-week SD | Within | 0.00 (−0.03, 0.03) | .854 | .890 | −0.01 (−0.03, 0.02) | .669 | .893 |  |
|  |  |  | Between | 0.07 (−0.01, 0.15) | .100 | .259 | 0.07 (−0.01, 0.15) | .109 | .300 |  |
|  | Total Steps | 2-week mean | Within | −0.05 (−0.08, −0.02) | .002 | .013 | −0.05 (−0.08, −0.02) | .003 | .019 |  |
|  |  |  | Between | −0.24 (−0.43, −0.05) | .012 | .052 | −0.24 (−0.43, −0.05) | .013 | .056 |  |
|  |  | 2-week SD | Within | 0.00 (−0.03, 0.03) | .829 | .890 | 0.00 (−0.03, 0.03) | .951 | .962 |  |
|  |  |  | Between | −0.03 (−0.21, 0.15) | .718 | .854 | −0.02 (−0.20, 0.16) | .805 | .957 |  |
|  | Sedentary Mins | 2-week mean | Within | 0.03 (0.00, 0.05) | .033 | .113 | 0.03 (0.00, 0.05) | .036 | .123 |  |
|  |  |  | Between | 0.15 (0.03, 0.26) | .013 | .052 | 0.14 (0.02, 0.25) | .019 | .076 |  |
|  |  | 2-week SD | Within | 0.02 (0.00, 0.05) | .097 | .259 | 0.03 (0.00, 0.05) | .052 | .164 |  |
|  |  |  | Between | 0.16 (0.07, 0.26) | <.001 | .009 | 0.16 (0.07, 0.25) | .001 | .011 |  |
|  | Very Active Mins | 2-week mean | Within | −0.03 (−0.06, 0.01) | .100 | .259 | −0.03 (−0.06, 0.01) | .155 | .376 |  |
|  |  |  | Between | 0.03 (−0.25, 0.31) | .824 | .890 | 0.02 (−0.25, 0.30) | .865 | .962 |  |
|  |  | 2-week SD | Within | 0.00 (−0.03, 0.04) | .879 | .890 | 0.00 (−0.03, 0.04) | .932 | .962 |  |
|  |  |  | Between | −0.18 (−0.43, 0.07) | .162 | .376 | −0.17 (−0.42, 0.09) | .198 | .416 |  |
|  | Heart Rate | 2-week mean | Within | −0.05 (−0.08, −0.03) | <.001 | .002 | −0.05 (−0.08, −0.03) | <.001 | .001 |  |
|  |  |  | Between | 0.03 (−0.11, 0.17) | .645 | .835 | 0.02 (−0.12, 0.16) | .786 | .957 |  |
|  |  | 2-week SD | Within | 0.00 (−0.03, 0.02) | .709 | .854 | 0.00 (−0.03, 0.03) | .962 | .962 |  |
|  |  |  | Between | 0.13 (0.03, 0.24) | .013 | .052 | 0.13 (0.03, 0.24) | .012 | .056 |  |
| PMQ-9 | Sleep Duration | 2-week mean | Within | −0.09 (−0.12, −0.06) | <.001 | <.001 | −0.08 (−0.11, −0.05) | <.001 | <.001 |  |
|  |  |  | Between | −0.13 (−0.23, −0.02) | .026 | .103 | −0.12 (−0.23, −0.01) | .039 | .144 |  |
|  |  | 2-week SD | Within | 0.01 (−0.02, 0.04) | .491 | .533 | 0.00 (−0.03, 0.03) | .834 | .834 |  |
|  |  |  | Between | 0.09 (−0.01, 0.19) | .064 | .190 | 0.08 (−0.02, 0.18) | .114 | .264 |  |
|  | Sleep Efficiency | 2-week mean | Within | 0.05 (0.02, 0.09) | <.001 | .006 | 0.05 (0.02, 0.08) | <.001 | .007 |  |
|  |  |  | Between | −0.03 (−0.13, 0.08) | .601 | .630 | −0.03 (−0.13, 0.08) | .608 | .669 |  |
|  |  | 2-week SD | Within | 0.05 (0.02, 0.08) | .002 | .012 | 0.04 (0.01, 0.08) | .005 | .027 |  |
|  |  |  | Between | 0.14 (0.05, 0.23) | .003 | .016 | 0.13 (0.04, 0.22) | .006 | .030 |  |
|  | Bedtime | 2-week mean | Within | 0.02 (−0.01, 0.05) | .117 | .271 | 0.02 (0.00, 0.05) | .096 | .256 |  |
|  |  |  | Between | 0.06 (−0.06, 0.19) | .293 | .416 | 0.05 (−0.07, 0.18) | .376 | .499 |  |
|  |  | 2-week SD | Within | 0.02 (−0.01, 0.05) | .213 | .360 | 0.01 (−0.02, 0.04) | .368 | .499 |  |
|  |  |  | Between | 0.08 (−0.03, 0.18) | .150 | .301 | 0.07 (−0.04, 0.17) | .201 | .369 |  |
|  | Wake Time | 2-week mean | Within | −0.07 (−0.11, −0.04) | <.001 | <.001 | −0.07 (−0.10, −0.03) | <.001 | .001 |  |
|  |  |  | Between | 0.06 (−0.07, 0.19) | .360 | .461 | 0.06 (−0.07, 0.19) | .364 | .499 |  |
|  |  | 2-week SD | Within | −0.04 (−0.07, 0.00) | .046 | .156 | −0.03 (−0.07, 0.00) | .046 | .156 |  |
|  |  |  | Between | 0.07 (−0.06, 0.21) | .287 | .416 | 0.06 (−0.08, 0.19) | .416 | .499 |  |
|  | REM % | 2-week mean | Within | −0.01 (−0.04, 0.02) | .494 | .533 | −0.01 (−0.04, 0.02) | .664 | .713 |  |
|  |  |  | Between | −0.15 (−0.26, −0.03) | .011 | .048 | −0.13 (−0.24, −0.02) | .022 | .098 |  |
|  |  | 2-week SD | Within | 0.03 (0.00, 0.06) | .069 | .190 | 0.02 (0.00, 0.05) | .098 | .256 |  |
|  |  |  | Between | 0.07 (−0.03, 0.17) | .182 | .333 | 0.07 (−0.03, 0.17) | .190 | .364 |  |
|  | Deep Sleep % | 2-week mean | Within | 0.01 (−0.02, 0.04) | .424 | .491 | 0.01 (−0.01, 0.04) | .345 | .499 |  |
|  |  |  | Between | 0.06 (−0.06, 0.18) | .362 | .461 | 0.06 (−0.07, 0.18) | .369 | .499 |  |
|  |  | 2-week SD | Within | 0.02 (−0.01, 0.05) | .162 | .310 | 0.02 (−0.01, 0.05) | .107 | .261 |  |
|  |  |  | Between | 0.09 (−0.01, 0.18) | .079 | .205 | 0.07 (−0.02, 0.17) | .144 | .302 |  |
|  | Awake % | 2-week mean | Within | −0.05 (−0.08, −0.02) | .003 | .014 | −0.05 (−0.08, −0.01) | .004 | .026 |  |
|  |  |  | Between | 0.02 (−0.09, 0.14) | .690 | .690 | 0.02 (−0.09, 0.14) | .693 | .726 |  |
|  |  | 2-week SD | Within | 0.05 (0.02, 0.09) | .001 | .010 | 0.05 (0.02, 0.08) | .004 | .026 |  |
|  |  |  | Between | 0.06 (−0.02, 0.14) | .135 | .283 | 0.06 (−0.02, 0.14) | .171 | .343 |  |
|  | Total Steps | 2-week mean | Within | 0.09 (0.05, 0.12) | <.001 | <.001 | 0.08 (0.05, 0.12) | <.001 | <.001 |  |
|  |  |  | Between | 0.04 (−0.14, 0.22) | .686 | .690 | 0.03 (−0.15, 0.21) | .756 | .773 |  |
|  |  | 2-week SD | Within | −0.03 (−0.06, 0.01) | .131 | .283 | −0.03 (−0.06, 0.01) | .099 | .256 |  |
|  |  |  | Between | −0.07 (−0.25, 0.10) | .405 | .481 | −0.07 (−0.25, 0.10) | .423 | .499 |  |
|  | Sedentary Mins | 2-week mean | Within | −0.03 (−0.05, 0.00) | .100 | .244 | −0.02 (−0.05, 0.01) | .127 | .280 |  |
|  |  |  | Between | 0.06 (−0.05, 0.17) | .273 | .414 | 0.07 (−0.05, 0.18) | .249 | .421 |  |
|  |  | 2-week SD | Within | 0.02 (−0.01, 0.05) | .231 | .377 | 0.01 (−0.02, 0.04) | .345 | .499 |  |
|  |  |  | Between | 0.06 (−0.04, 0.15) | .254 | .400 | 0.04 (−0.05, 0.14) | .359 | .499 |  |
|  | Very Active Mins | 2-week mean | Within | 0.03 (−0.01, 0.07) | .194 | .341 | 0.02 (−0.02, 0.06) | .235 | .414 |  |
|  |  |  | Between | 0.11 (−0.14, 0.36) | .377 | .461 | 0.10 (−0.15, 0.35) | .446 | .503 |  |
|  |  | 2-week SD | Within | 0.04 (0.00, 0.09) | .032 | .116 | 0.04 (0.00, 0.08) | .037 | .144 |  |
|  |  |  | Between | −0.11 (−0.35, 0.13) | .370 | .461 | −0.10 (−0.34, 0.14) | .427 | .499 |  |
|  | Heart Rate | 2-week mean | Within | 0.03 (0.00, 0.06) | .066 | .190 | 0.02 (0.00, 0.05) | .098 | .256 |  |
|  |  |  | Between | −0.04 (−0.17, 0.08) | .496 | .533 | −0.05 (−0.17, 0.07) | .431 | .499 |  |
|  |  | 2-week SD | Within | 0.01 (−0.02, 0.04) | .342 | .461 | 0.01 (−0.02, 0.04) | .405 | .499 |  |
|  |  |  | Between | 0.18 (0.08, 0.28) | <.001 | .005 | 0.17 (0.07, 0.27) | <.001 | .007 |  |
| Standardized coefficients from 22 linear mixed-effects models per column (between- and within-person components of the 2-week mean and SD of one Fitbit domain, random intercept for participant). Full score: PHQ-9 or PMQ-9 total (1391–1407 assessment occasions per model). Without sleep item: PHQ-9 total without item 3 or PMQ-9 total without item 1 (1391–1407 occasions). Models adjusted for: age, baseline, sex, any_antipsychotic_bsl1_bsl2_interval, lithium_bsl1_bsl2_interval. Assessment occasions with at least 7 nights of Fitbit sleep data in the 14-day window. Adjusted p: Benjamini–Hochberg false discovery rate, applied within each column across all Fitbit estimates of the same outcome. Change compares unadjusted p < .05 between the two columns and is blank when an estimate is significant in both or in neither. | | | | | | | | | | |

**Supplemental Figure 1. Between Person Correlations**
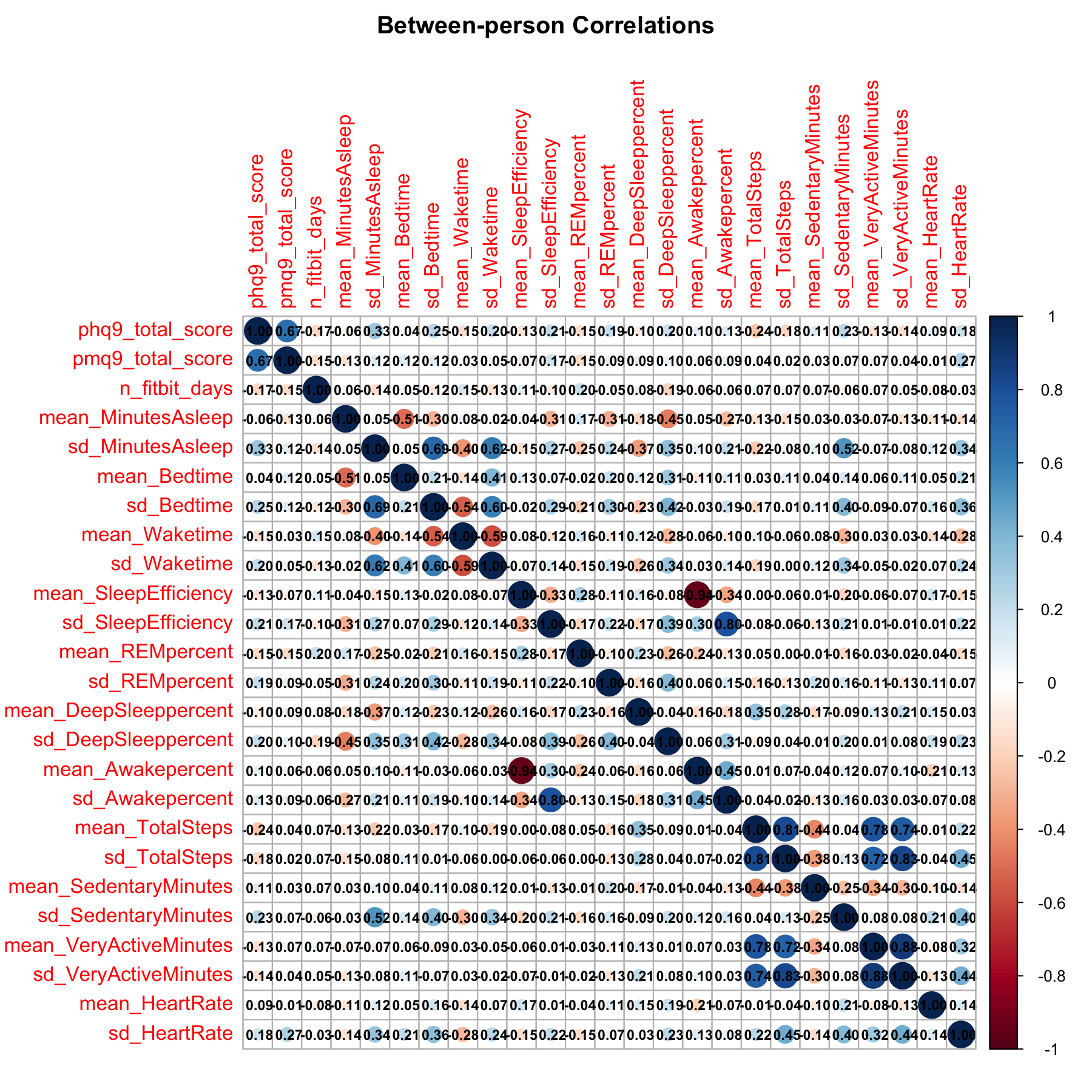

**Supplemental Figure 2. Within Person Correlations**

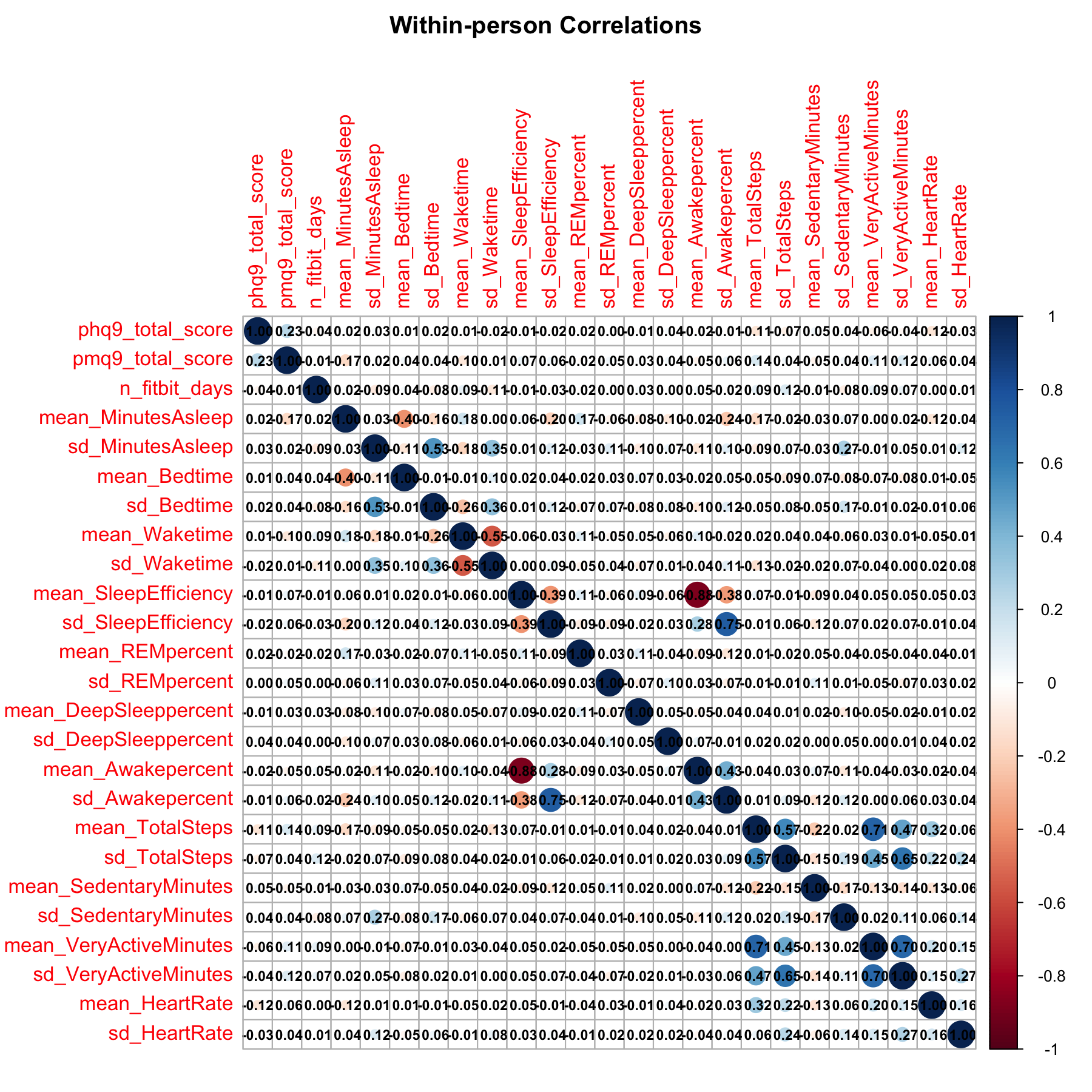
